# A Semi-Supervised Method for Cleaning Longitudinal Electronic Scale Weight Data

**DOI:** 10.64898/2026.12.04.26369708

**Authors:** Zibo Tian, Kathryn M. Ross, Peihua Qiu

## Abstract

Dense longitudinal data streams from digital health devices provide rich information on individual trajectories, but they are often contaminated by measurement error and contaminating data sources. In connected electronic scale (e-scale) weight data, such contamination may arise from nonstandard weighing behaviors, device malfunctions, or measurements contributed by non-study individuals, leading to biased trajectory estimation. We propose a semi-supervised data-cleaning approach to recover underlying trajectories from observed longitudinal data. Using e-scale weight data from the Project STAR weight maintenance trial, we demonstrate that the proposed method improves the retention of valid observations and enhances subsequent longitudinal model estimation, compared with several representative data-cleaning alternatives.

## 1 Introduction

With the rapid expansion of digital health technologies, dense longitudinal data streams have become increasingly prevalent in biomedical and behavioral research. Smartphones, wearable sensors, connected home devices, and mobile health applications now enable the continuous or high-frequency collection of physiological, behavioral, and environmental measurements in real-world settings (Dunn et al., 2018; Hicks et al., 2019; Morita et al., 2023). These technologies generate rich, time-resolved data outside traditional clinical environments, supporting applications such as continuous glucose monitoring for diabetes management, accelerometer-based physical activity tracking, and heart rate and sleep monitoring via wearable devices. They also facilitate ecological momentary assessment of psychological states and repeated self-monitoring of body weight using connected scales and mobile applications (Shiffman et al., 2008; Piwek et al., 2016; Farias et al., 2020). As a result, these datasets often comprise hundreds or thousands of observations per individual, offering unprecedented opportunities to investigate within-person dynamics, disease progression, and behavioral change over time (Daniore et al., 2024).

Nevertheless, dense real-world data streams are often characterized by irregular measurement intervals, variable data quality, and measurement errors or artifacts arising from device malfunction, user behavioral change, and contextual factors inherent to uncontrolled environments (Hicks et al., 2019; Bent et al., 2020). Consequently, digital health datasets frequently contain invalid or contaminated observations, including those generated by sensor errors, shared-device usage, environmental interference, or nonstandard measurement procedures. If left unaddressed, such contamination can substantially distort estimated trajectories and compromise downstream statistical modeling and inference.

In this paper, we propose a data-cleaning method for preprocessing observed longitudinal data streams that are susceptible to contamination from heterogeneous sources. The objective is to identify and remove invalid measurements, thereby producing a cleaned dataset suitable for downstream data analyses. This work is motivated by the longitudinal weight data collected in the Support and Tracking to Achieve Results (STAR) randomized clinical trial study, which evaluates interventions for long-term weight-loss maintenance (Ross et al., 2024, 2025). In this study, participants were provided with connected BodyTrace e-scales and asked to self-weigh regularly, generating high-frequency weight measurements over extended follow-up periods. While these data streams offer valuable insights into individual weight trajectories, they are also subject to multiple sources of contamination inherent to real-world self-monitoring. For example, measurements may reflect use of the device by other household members, deviations from standardized weighing procedures (e.g., weighing at different times of day or while holding objects), or transient device malfunctions. Although a small subset of measurements was obtained under controlled conditions and monitored by trained staff, serving as reliable reference values, the majority of observations arise from routine self-weighing and may therefore contain substantial contaminations.

A common approach to analyzing such data is to estimate a smooth trajectory for each participant using methods such as splines or locally weighted scatterplot smoothing (LOESS), and then identify outliers based on large residuals from the fitted trend (Mehrang et al., 2015). However, these single-trajectory approaches implicitly assume that all observations arise from a single data source with zero-mean noise. When contamination occurs in a structured segment—for example, when measurements from another individual are repeatedly recorded over a certain period—the fitted trend may deviate systematically from the true trajectory. As a result, both clusters of observations may exhibit large residuals and be incorrectly flagged as outliers, leading to the removal of valid measurements and distortion of the estimated trajectory. These limitations motivate the development of the proposed method that explicitly accounts for contaminating data sources when cleaning dense longitudinal data streams.

To address these limitations and leverage information from reliable reference measurements, we propose a semi-supervised data-cleaning method for recovering the underlying weight trajectory from dense and potentially contaminated longitudinal observations. The procedure begins by fitting a penalized spline model to the original data and computing residuals for each observation. These residuals are then used to identify a time window that is likely to contain systematic contamination from another data source. Within this window, a Gaussian mixture model with a time-varying mean function is fitted to separate the target weight trajectory from a contaminating component, enabling the detection and removal of a cluster of contaminating observations. Reliable staff-confirmed study assessment weights are incorporated through deterministic cluster membership, resulting in a semi-supervised classification framework. After removing the cluster of contaminating observations, the remaining observations are further refined using an iterative smoothing procedure based on penalized spline regression with progressively stricter residual thresholds. Finally, duplicate measurements within the same day may optionally be removed to produce a cleaned time series suitable for subsequent analyses.

The remainder of this paper is organized as follows. Section 2 describes the e-scale weight data collection process and presents the proposed data-cleaning method in detail. Section 3 evaluates the performance of several data-cleaning strategies, including variants of the proposed method that do or do not incorporate data clustering and reliable reference information from measurements taken by trained staffs, and illustrates the advantages of the proposed method through summary statistics and representative individual examples. Finally, Section 4 discusses the key strengths and potential generalizability of the proposed method, and concludes with remarks on future applications and methodological extensions.

## 2 Project STAR and the Proposed Data Cleaning Method

### 2.1 Project STAR and the e-scale weight data

The motivating dataset for this study was collected as part of the Project STAR randomized clinical trial, which evaluated interventions for long-term weight-loss maintenance among adults with obesity. The trial consisted of two phases. In the first phase, 449 enrolled participants completed a 16-week lifestyle weight-loss program designed to achieve clinically meaningful weight loss through caloric restriction and increased physical activity. A total of 255 participants who successfully lost at least 5% of their baseline weight during this initial phase were subsequently randomized into a 20-month extended-care maintenance trial comparing two intervention schedules: an adaptive schedule (*N* = 128), in which support sessions were triggered when participants were identified as being at high risk for weight regain, and a static schedule (*N* = 127), consisting of monthly intervention sessions (Ross et al., 2025). Participants were recruited across multiple cohorts between 2019 and 2024 and provided informed consent under protocols approved by the University of Florida Institutional Review Board.

Throughout the study, participants were asked to self-monitor their body weight using study-provided BodyTrace cellular e-scales, which automatically transmitted measurements to research servers. Participants were instructed to weigh themselves regularly—ideally first thing in the morning after voiding and before eating or drinking, while wearing light clothing and no shoes (Ross et al., 2024). In addition to these routine self-weighing measurements, assessment weights were collected during scheduled visits at key study milestones, including baseline, month 4 (end of the initial intervention), month 12, and month 24. At these visits, body weight was measured according to a standardized protocol: participants stepped on and off the study-provided scale three times, and the two closest readings were averaged to obtain the final assessment weight. In the e-scale dataset, these measurements were explicitly labeled as staff-confirmed weights, reflecting that they were obtained under controlled conditions following procedures administered by trained study personnel. These labeled measurements served as the primary outcome measures in the clinical trial analyses and provide relatively reliable reference observations compared with the dense stream of routine self-weighing data collected throughout the study period.

As a result of this study design, the dataset contains dense longitudinal weight records for each participant, often comprising hundreds of time-stamped measurements collected over the course of the study. Table 1 summarizes key descriptive statistics of the weight records across participant groups, including the total number of observations, the number of staff-confirmed weights, the average number of daily measurements, and the number of days with recorded self-weighing activity before and after the month 4 assessment.

**Table 1:** Medians (interquartile ranges) of selected summary statistics describing the density of weight measurements across three participant groups.

|  | Ineligible for Randomization | Static Schedule | Adaptive Schedule |
|---|---|---|---|
| Total number of measurements | 133.10 (77.85) | 655.54 (369.43) | 642.80 (279.44) |
| Number of staff-confirmed weights | 3.49 (0.86) | 7.39 (1.09) | 7.55 (0.79) |
| Average number of daily measurements | 1.48 (0.52) | 1.40 (0.46) | 1.30 (0.35) |
| Number of days with observations before month-4 visit | 80.82 (28.54) | 107.75 (14.25) | 108.30 (11.71) |
| Number of days with observations after month-4 visit | 14.23 (17.94) | 358.60 (180.10) | 387.88 (157.48) |

Participants who were not eligible for randomization had substantially fewer total number of observations and staff-confirmed weights by design, as they did not proceed to the extended weight-maintenance phase. Even during the initial phase (prior to month-4 visit), these participants had fewer self-weighing days compared with those who were later randomized. In contrast, participants assigned to the static and adaptive schedules exhibit highly similar measurement patterns. Both groups have comparable total numbers of observations, numbers of staff-confirmed weights, and numbers of days with self-weighing activity, reflecting the similar follow-up schedules and self-monitoring expectations across the two weight-maintenance conditions.

### 2.2 Proposed data cleaning method

While the rich dataset of Project STAR enables detailed analysis of individual weight trajectories, routine self-weighing measurements are collected in uncontrolled home environments and may therefore contain erroneous or contaminated observations. Severe contamination may arise from frequent measurements under nonstandard weighing conditions or from use of the scale by non-study individuals, whereas moderate contamination may result from occasional device failures. These challenges motivate the development of robust data cleaning procedures to recover underlying weight trajectories from dense but potentially contaminated longitudinal data.

The proposed data-cleaning method consists of three main steps: (i) identification of a time window susceptible to severe data contamination, (ii) a semi-supervised clustering step to detect and remove clusters of contaminating measurements arising from problematic data sources (e.g., other household members), and (iii) a smoothing-based refinement stage to remove isolated outliers.

Specifically, in the first step, a penalized spline model is fitted to the original weight data for each subject within the generalized additive model (GAM) framework (Wood, 2017), and the corresponding residuals are computed. These residuals are then used to identify a time interval that may contain measurements from both the target subject and external sources. To this end, we enumerate candidate time windows over the observation time grid and, for each window, evaluate the ratio of data dispersion within the window to that outside the window, where dispersion is measured using the median absolute deviation (MAD), defined as the median of the absolute deviations from the median.

The MAD is a robust measure of variability, which we adopt to emphasize sustained increases in variability indicative of contamination from external data sources, while remaining insensitive to occasional outliers that have limited influence on the spline fit. The window with the highest MAD ratio is selected as the candidate contamination interval. If the maximum MAD ratio is below 2, we conclude that no clearly contaminated window is present and proceed directly to Step 3.

The second step models the observed weights within the selected time window using a Gaussian mixture model with time-varying component means. For a given study participant with *n*^*\**^ observations in this window, let {(*w*_*j*_, *t*_*j*_), *j* = 1, …, *n*^*\**^} denote the recorded weights and measurement times. Because weight data collected in self-weighing settings may originate from contaminating sources, we assume that each observation arises either from the participant’s weight trajectory or from a contaminating source. This leads to a two-component mixture model

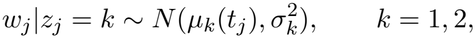

where *z*_*j*_ denotes the latent component membership.

The component-specific mean functions are modeled using spline bases,

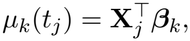

Where **X**_*j*_ is the spline design vector evaluated at time *t*_*j*_ and ***β***_*k*_ is coefficient vector. Model coefficients are estimated via an expectation–maximization (EM) algorithm (Dempster et al., 1977). In the E-step, posterior probabilities of component membership are computed for each observation. In the M-step, the model coefficients, component variances, and mixing proportions are updated using weighted least squares and likelihood-based procedures. Staff-confirmed weights obtained during scheduled clinical assessments are treated as observations with pre-specified membership in the primary component of the given participant and are incorporated into the estimation procedure to help recover the participant’s weight trajectory.

While the first step identifies a time window with elevated residual variability, such patterns may also reflect genuine short-term weight fluctuations due to lifestyle changes or other transient factors, such as rapid weight change associated with dietary adjustments or illness. To address this ambiguity, the second step considers both a single-component model (*K* = 1) and a two-component mixture model (*K* = 2).

The component mean functions *µ*_*k*_(*t*) are represented using spline bases, with flexibility controlled by their degrees of freedom. For the two-component model, separate degrees of freedom (*df*_1_,*df*_2_) are allowed for the two components, and multiple combinations of (*df*_1_,*df*_2_) are evaluated. Model selection is performed using the integrated completed likelihood (ICL) criterion, which extends the Bayesian information criterion (BIC) by incorporating a penalty for uncertain component assignments (Biernacki et al., 2000). Compared with BIC alone, the ICL criterion favors models with well-separated components and discourages the selection of spurious mixture structures driven by a small number of atypical observations. Algorithm 1 summarizes the details of Step 2.

After removing clusters of contaminating measurements, the remaining observations may still contain isolated measurements that deviate substantially from the participant’s underlying weight trajectory. To further refine the dataset, we apply an iterative residual screening procedure based on penalized splines (Wood, 2017). For each subject, we fit a model of the form

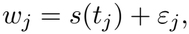

where *s*(*t*) is a smooth function of time estimated via penalized spline smoothing. Residuals from the fitted model are then used to identify implausible measurements.

Rather than applying a single strict threshold, we adopt a stepwise screening strategy with progressively tighter residual criteria. Specifically, four sequential thresholds are applied, corresponding to 0.3, 0.2, 0.1, and 0.03 times the median of the currently retained weight observations. At each stage, observations with absolute residuals exceeding the corresponding threshold are removed, after which the penalized spline model is refitted to the remaining data before proceeding to the next step. The final threshold of 0.03 is chosen as a conservative tolerance reflecting the approximate magnitude of short-term physiological fluctuations commonly observed in daily self-weighing data. Although this value is not derived from a formal theoretical rule, it serves as a practical heuristic for distinguishing small, physiologically plausible variations from implausible deviations. This gradual refinement helps preserve valid measurements while systematically eliminating the ones that are inconsistent with the estimated weight trajectory.

Figure 1 provides a schematic overview of the proposed data-cleaning method, illustrating the key steps of the procedure.

**Figure 1:**
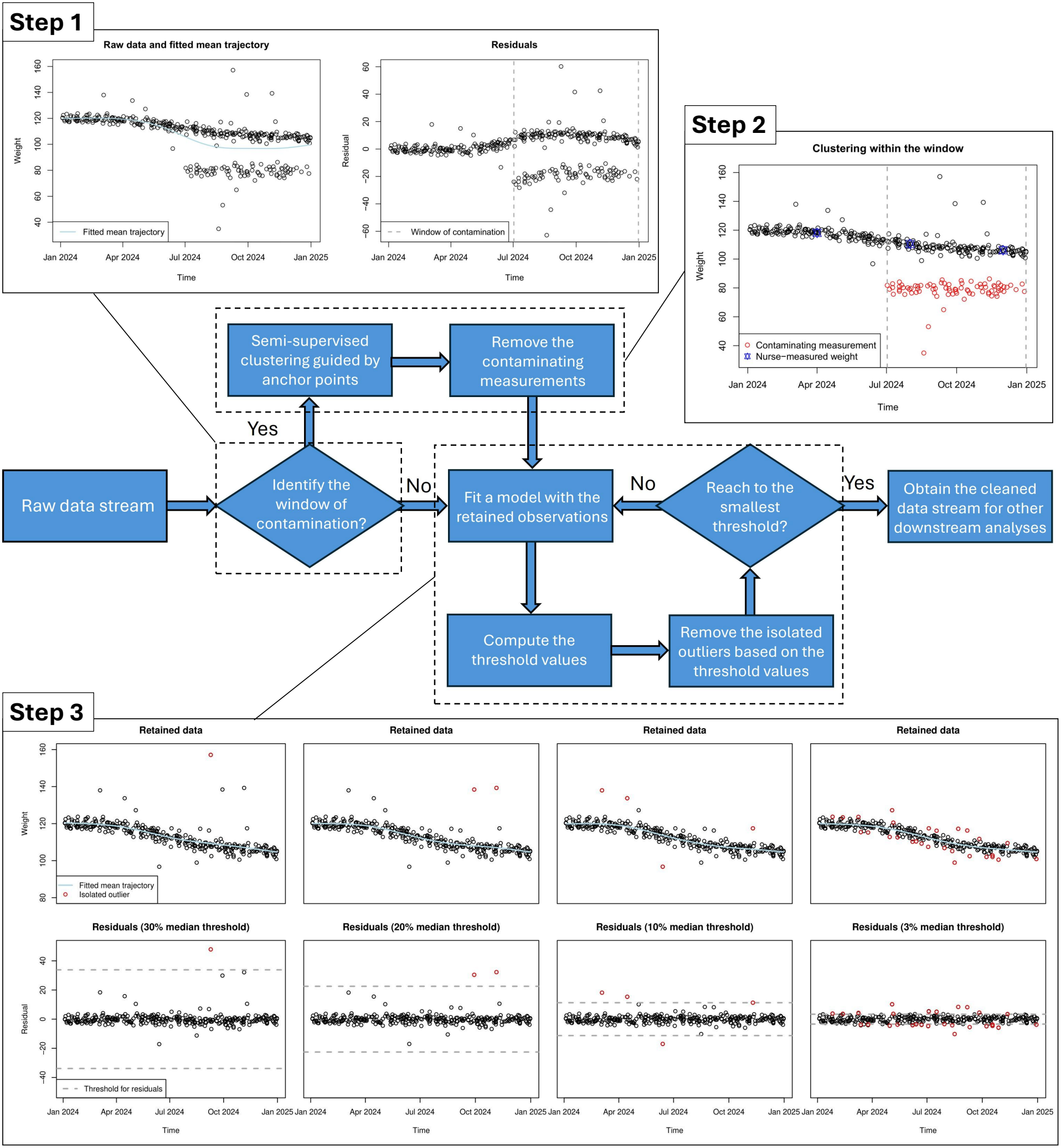
Illustration of the proposed data-cleaning method. The diagram summarizes the three-step procedure, including contamination window identification, semi-supervised clustering, and iterative refinement.

#### Algorithm 1

Semi-supervised data clustering algorithm

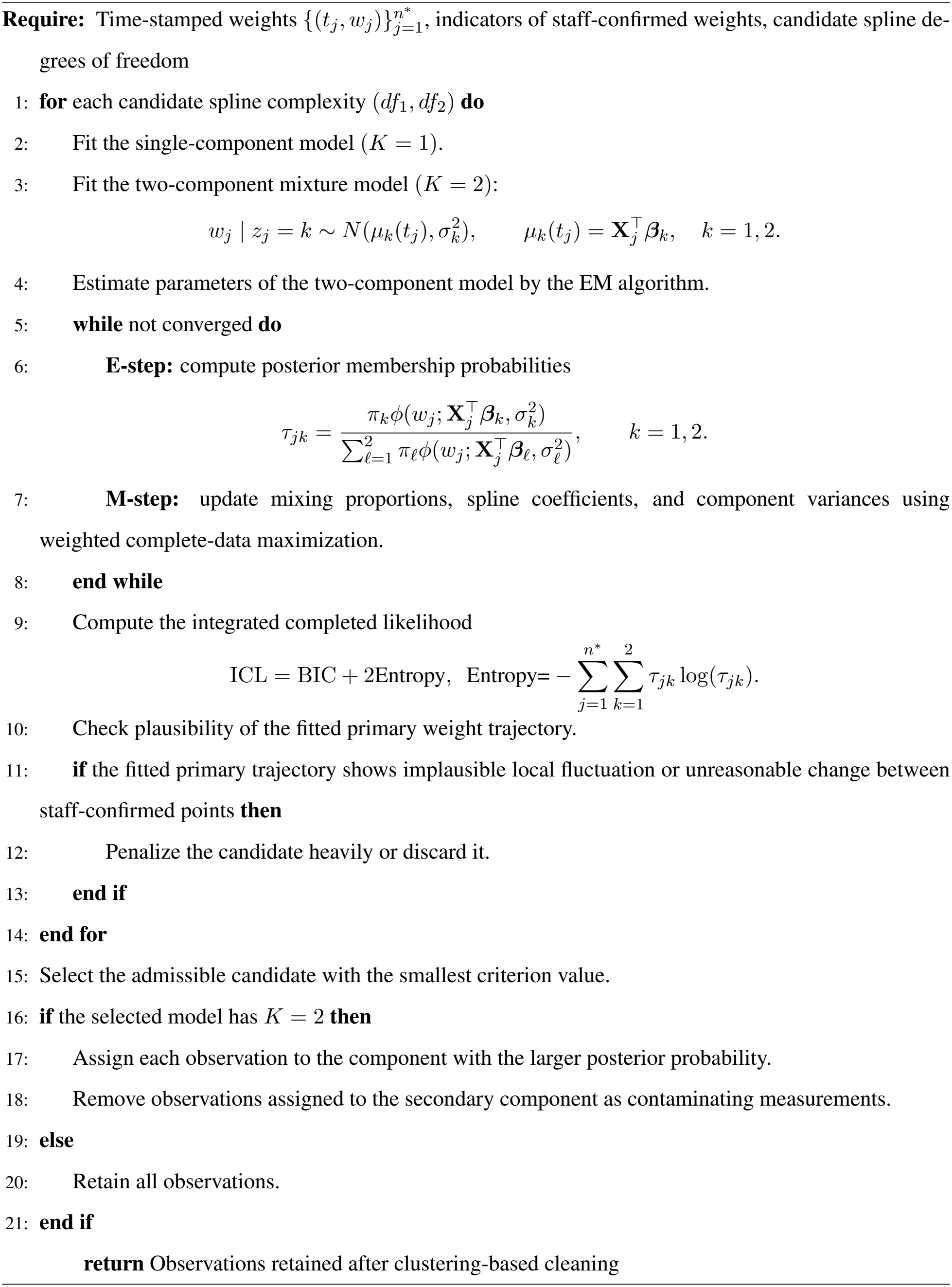

### 2.3 Practical guidelines on choosing some parameters

In the first step, we recommend imposing constraints on candidate time windows to ensure stable and efficient selection. Specifically, for a participant with *n* observations, the ordered observations are first partitioned into consecutive segments of size min{10, ⌈0.05*n*⌉}. If the final segment contains fewer than half of this segment size, it is merged with the preceding segment. Candidate windows are then defined as unions of one or more contiguous segments, with the additional requirement that each window contains at least two adjacent segments and leaves at least 10% of the observations outside the window. While the MAD ratio threshold of 2 serves as a conservative criterion for triggering the removal of a cluster of outliers, larger thresholds may be used when greater tolerance to outliers is desired.

In the second step, clustering performance depends on the specification of spline complexity for the component mean functions. We recommend using a relatively wide range of degrees of freedom for the primary trajectory component and a more restricted range for the contamination component. The primary component is intended to capture the participant’s underlying weight trajectory and therefore requires sufficient flexibility to model gradual temporal changes. In contrast, the contamination component represents the temporal pattern of erroneous measurements; limiting its flexibility helps prevent overfitting to such observations.

## 3 Results

### 3.1 Overall performance

In this section, we evaluate the performance of the proposed data-cleaning method using real-world weight data from 255 participants eligible for randomization in the Project STAR weight maintenance study. We compare the proposed method (M4) with three simplified versions (M1-M3) that represent common approaches used in similar applications. As shown in Table 1, participants who were ineligible for randomization have substantially sparser e-scale weight measurements during the weight maintenance period (Month 4 onward), making reliable trajectory recovery and method comparison less informative for this subgroup.

M1 represents a basic approach in which a penalized spline model is fitted to the original weight data, and observations with residuals exceeding 3% of the subject-specific median weight are removed as outliers. M2 extends this approach by applying a sequence of thresholds (i.e., 0.3, 0.2, 0.1, and 0.03 times the median weight) in a stepwise refinement procedure, repeatedly refitting the model and removing outliers, as described in Step 3 of the proposed method in Subsection 2.2. M3 corresponds to a simplified version of the proposed method that omits the initial identification of a contaminated time window; consequently, Step 2 is applied to all observations.

To compare these methods, we define two summary measures. The first is the estimation error, defined for each participant as the mean absolute difference between the estimated weight trajectory (fitted to the cleaned data) and the staff-confirmed weights, evaluated at the corresponding measurement times. Although a fully reliable ground truth is not available, staff-confirmed weights provide the most reliable reference in this setting. The second measure is the worst retention rate, defined as the minimum proportion of retained (non-flagged) observations within any sliding window of length 50 along the original data stream. This metric captures the most aggressive local data removal behavior of each method.

It is important to note that neither measure alone fully reflects method performance. A method that achieves low estimation error may do so by excessively removing observations, including valid ones, thereby compromising data integrity. Consequently, meaningful comparison requires balancing estimation accuracy with the ability to retain plausible observations.

Figure 2 compares the four methods in terms of estimation error and worst retention rate using violin plots, which display the full distribution of each summary measure while also providing standard boxplot summaries, including the median, interquartile range (IQR), and whiskers. In addition, for each method, participants with the poorest performance, defined as those in the upper 5% of estimation error or the lower 5% of worst retention rate, are explicitly labeled to highlight extreme cases and facilitate comparison among methods.

**Figure 2:**
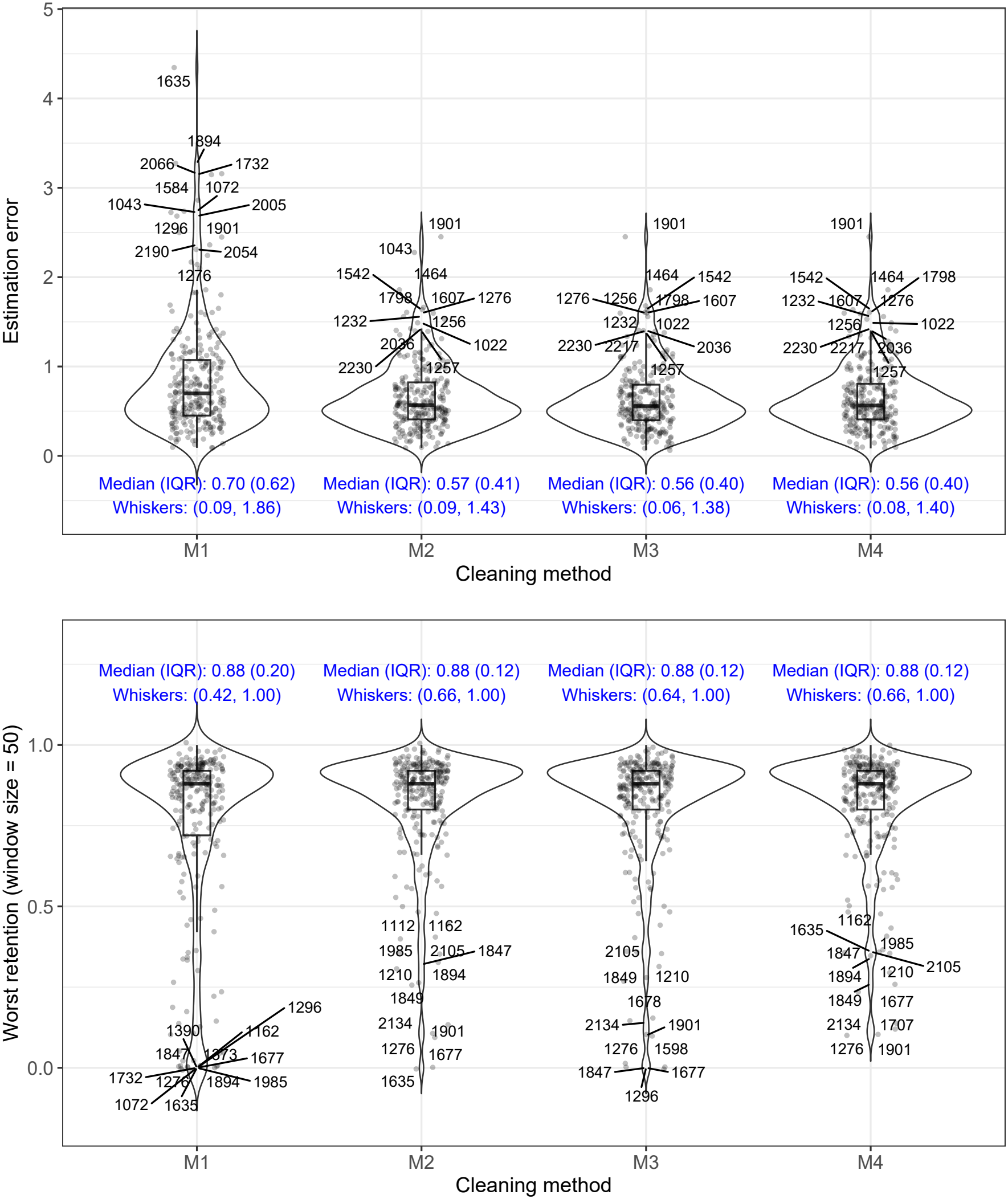
Comparison of four data-cleaning methods (M1-M4) in terms of estimation error and worst retention rate across 255 study participants. Violin plots display the distribution of each summary measure, with overlaid boxplots. For each method, patients with the worst performance, defined as those in the upper 5% of estimation error or the lower 5% of worst retention rate, are explicitly labeled.

For estimation error, M1 performs substantially worse than the other methods, with a noticeably higher median and greater variability. M2 shows moderate improvement over M1 but still exhibits slightly larger errors than M3 and M4, which perform similarly and achieve the lowest overall error levels. A similar pattern is observed for worst retention rate: M1 yields lower retention rates for certain subjects (cf., the lower tail of its violin plot), indicating more aggressive data removal for them. Although M2, M3, and M4 have nearly identical median worst retention rate, M4 demonstrates improved lower-tail performance, with higher retention among the worst-performing subjects. These results suggest that M1 tends to over-remove observations, including many valid weight measurements, leading to an overly smoothed estimated trajectory and, consequently, larger estimation errors. As a comparison, M4 balances estimation error and retention rate well.

A closer examination of Figure 2 reveals that the differences among the four methods are largely driven by a subset of subjects exhibiting extreme behavior. For example, subject 1043 ranks among the worst-performing individuals under M1 and M2 in terms of estimation error but is no longer flagged as extreme under M3 and M4, indicating improved trajectory recovery. Similarly, subject 1677 shows a clear improvement in worst retention rate from M1 to M4, reflecting the advantage of more targeted removal of contaminating observations.

### 3.2 Subject-level comparison

Next, we provide examples of individual participants to highlight the importance of identifying a time interval of systematic contamination and avoiding excessive global filtering – both key features of the proposed method. Figure 3 presents an illustrative comparison of the four methods for a representative participant (ID 1677). Panels (A) and (B) show the outliers identified by M1 and M2, respectively, along with the observations retained after applying these methods. Panel (C) displays the results of M3, where a mixture model is fitted to the entire time series to detect contaminating measurements arising from external sources, together with the estimated mean trajectories of the two clusters. Panel (D) further presents the isolated outliers identified by M3 in a subsequent refinement step. Panel (E) illustrates the proposed method (M4), which first identifies a time window containing severe contamination and then performs clustering within this window, along with the corresponding estimated mean trajectories. Finally, Panel (F) shows the isolated outliers detected by M4 in the final refinement stage.

**Figure 3:**
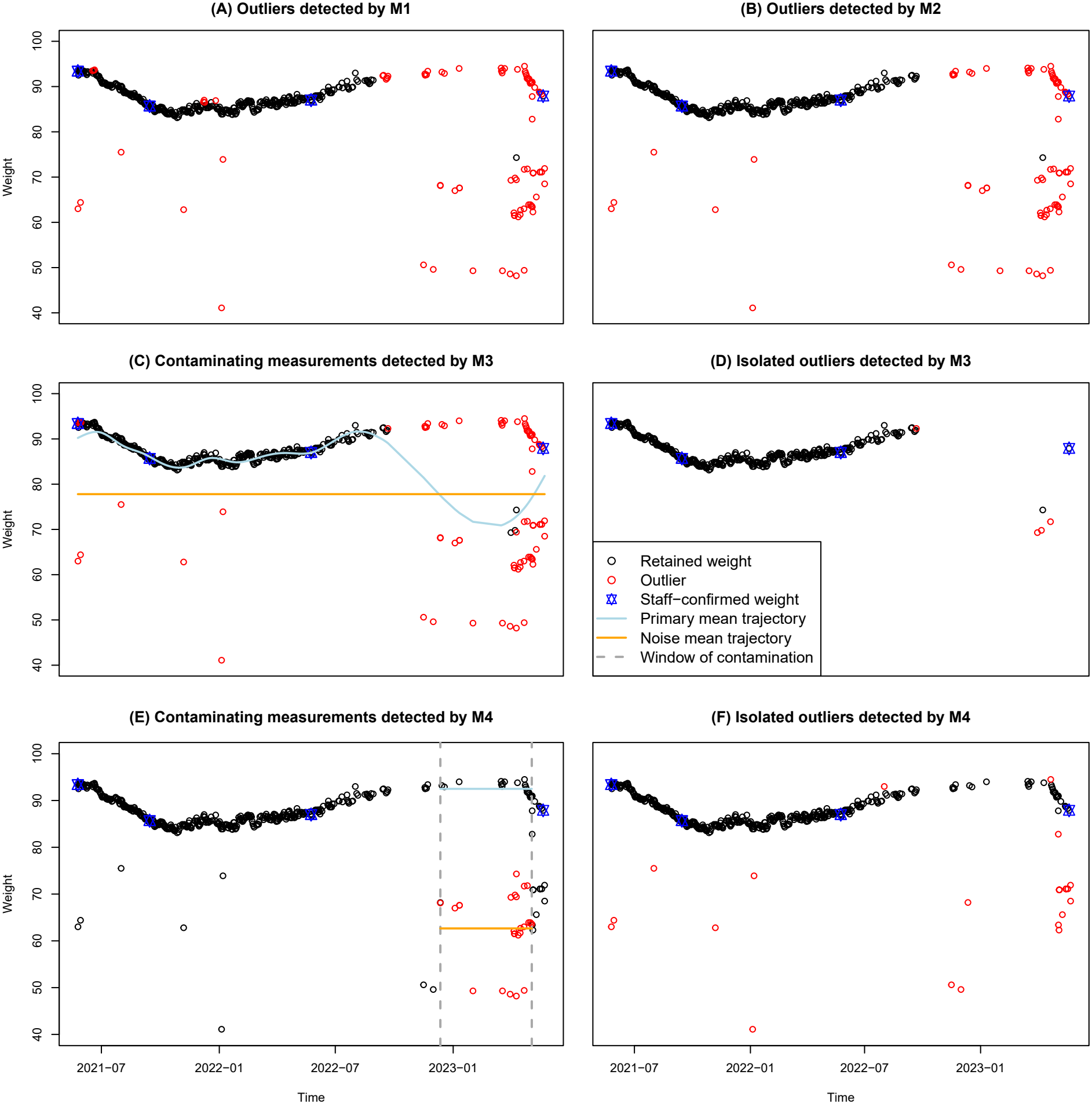
Comparison of the four data-cleaning methods (M1-M4) for a representative participant (ID 1677). Panels (A)-(F) illustrate the identification of contaminating measurements and isolated outliers, along with the corresponding estimated weight trajectories under each method. Staff-confirmed weights are also shown in the plots.

From the figure, it is evident that a substantial number of anomalous observations emerge after October 2022, forming a cluster of contaminating data. Methods M1 and M2, which rely on fitting a single flexible trajectory to the entire dataset, are heavily influenced by these contaminating observations, resulting in a downward bias in the estimated mean trajectory. As shown in Panel (C), even with the inclusion of staff-confirmed weights, the estimated mixture model in M3 remains affected by the global data structure, leading to distorted trajectory estimates and the misclassification of many plausible observations (e.g., those after October 2022) as part of the contaminating cluster. In contrast, the proposed method M4 effectively localizes the contaminated time window before applying mixture modeling for local data clustering, thereby successfully avoiding unnecessary removal of valid observations.

Figure 4 provides another illustrative example for a representative participant (ID 1296), where a cluster of frequently measured, suspicious observations emerges after approximately August 2021. Method M1 again removes a substantial number of reasonable observations, resulting in overly aggressive filtering. Method M2 better preserves the overall trajectory but still removes some observations that lie close to the staff-confirmed observations, indicating potential over-sensitivity to local deviations. For M3, fitting a mixture model over the entire time interval leads to distortion from localized cluster patterns, as the global clustering is influenced by the contaminated data in a local time window. In contrast, the proposed method M4 first localizes the contaminated time window and then performs clustering within that window, effectively mitigating the impact of the contaminating data while preserving the underlying weight trajectory well.

**Figure 4:**
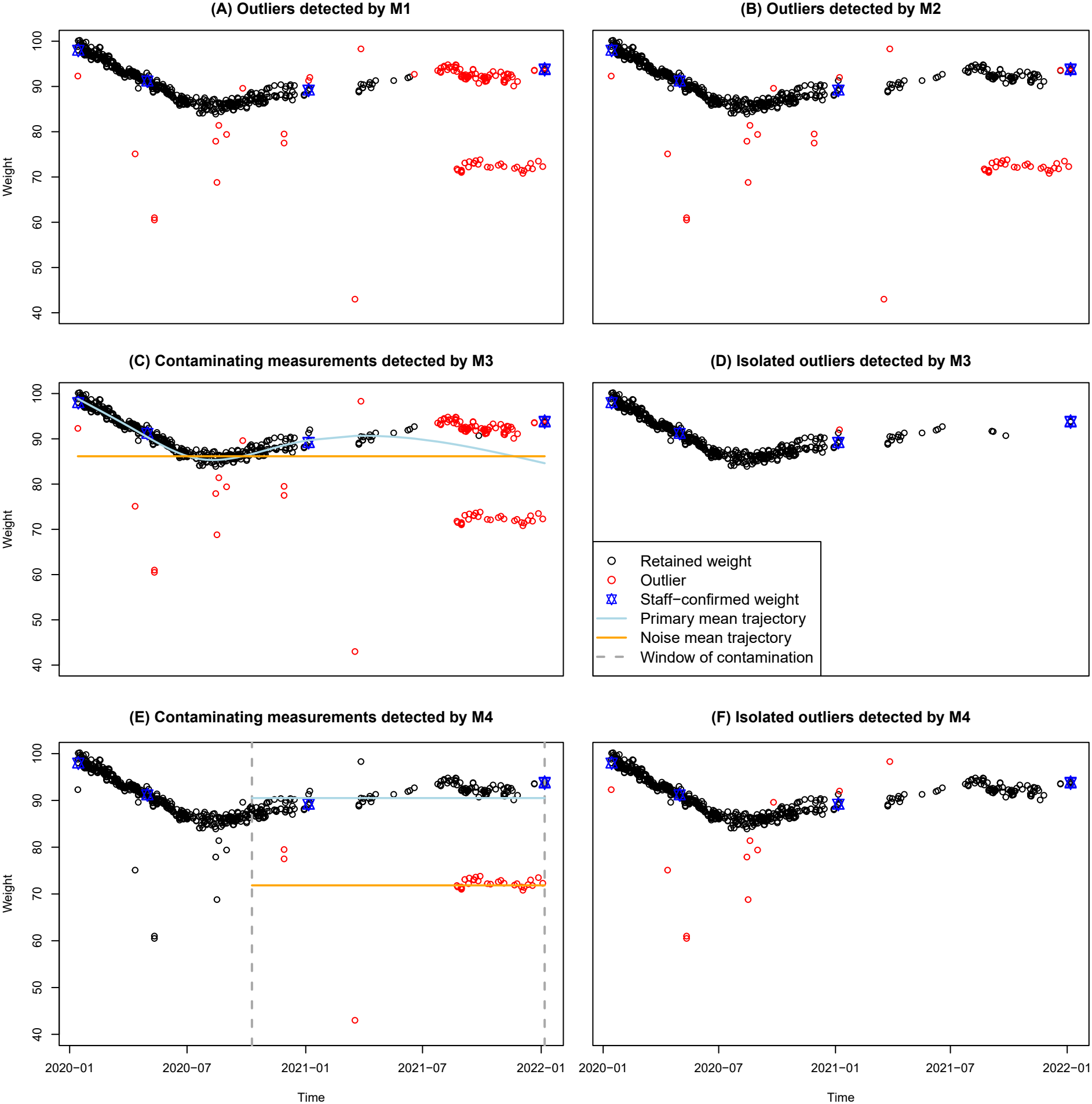
Comparison of the four data-cleaning methods (M1-M4) for a representative participant (ID 1296). Panels (A)-(F) illustrate the identification of contaminating measurements and isolated outliers, along with the corresponding estimated weight trajectories under each method. Staff-confirmed weights are also shown in the plots.

Figure 5 illustrates a case (participant ID 1849) in which no distinct local contamination window is identified in Stage 1, and the procedure proceeds directly to the third step for data refinement. In this setting, outliers occur intermittently across the entire time range rather than forming a concentrated cluster. As a result, Step 3 effectively removes these sporadically occurring outliers while preserving the overall trajectory. In contrast to the previous examples where localized contamination drives the differences among methods, M3 and M4 perform similarly in this case, as the occasional erroneous observations can still be adequately captured by the global spline modeling in M3.

**Figure 5:**
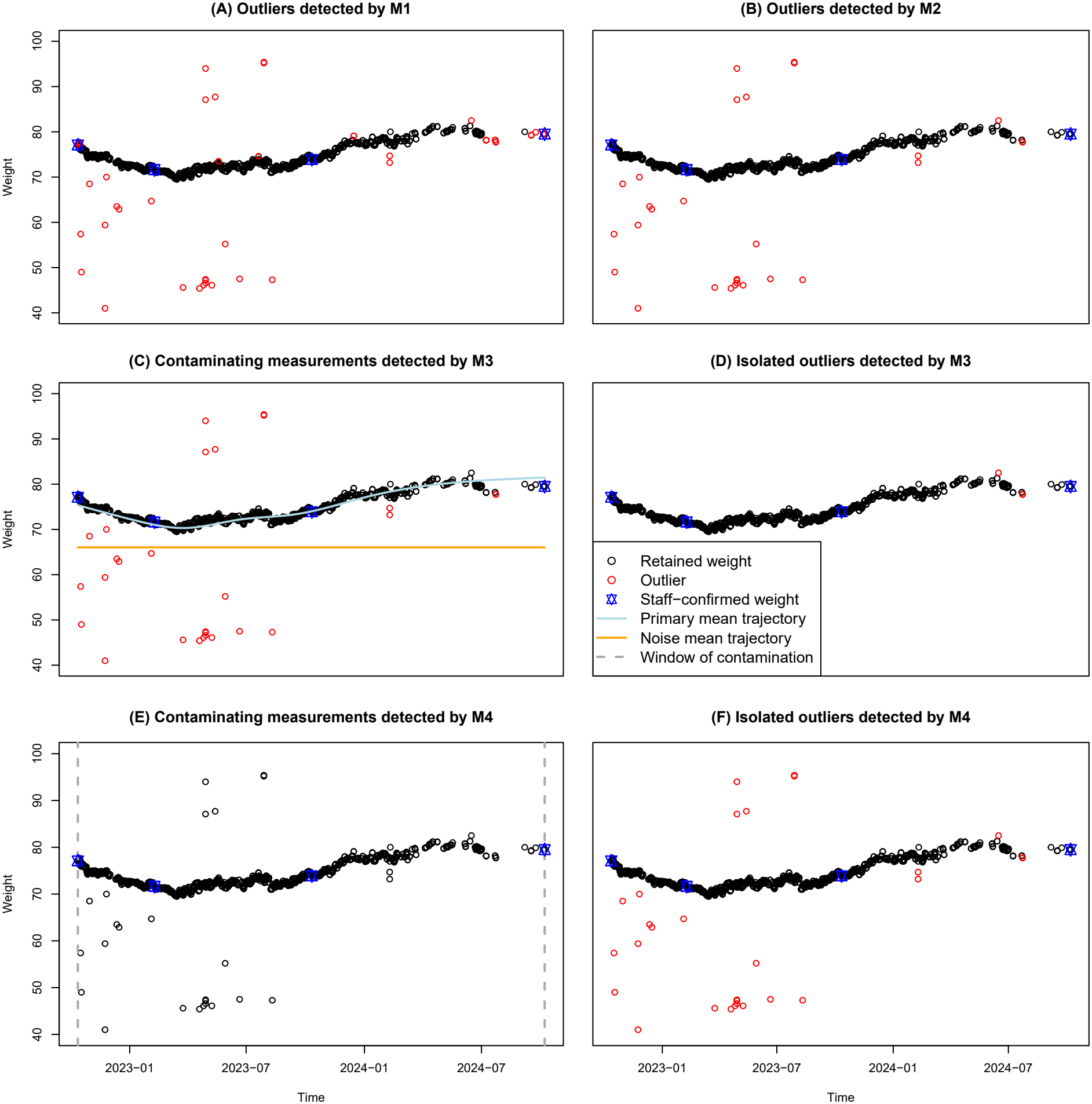
Comparison of the four data-cleaning methods (M1-M4) for a representative participant (ID 1849). Panels (A)-(F) illustrate the identification of contaminating measurements and isolated outliers, along with the corresponding estimated weight trajectories under each method. Staff-confirmed weights are also shown in the plots.

## 4 Discussion

This paper proposes a three-step data-cleaning method for preprocessing dense longitudinal weight data collected in real-world settings. The procedure first identifies a time window likely to contain contaminating measurements in the entire window. Within this window, a semi-supervised mixture modeling approach is employed to distinguish the actual weight trajectory from a cluster of contaminating observations, such as those arising from nonstandard weighing behavior or measurements contributed by non-study individuals. Staff-confirmed weights serve as reliable reference that helps the identification of the actual weight trajectory, providing a critical source of supervision that stabilizes the mixture-model-based clustering procedure and reduces ambiguity in cluster assignment, which is one of the key innovations of the proposed framework. Finally, a spline-smoothing-based refinement step removes isolated outliers that remain after the initial cleaning. Together, these steps yield a robust and interpretable framework for deleting contaminating observations and recovering actual weight trajectories for subsequent data analysis.

A key step of the proposed method is the identification of a local contaminated window in the first stage, which plays a crucial role in stabilizing the subsequent data clustering and removal of the contaminating observations in that window. For many study participants, observations in earlier periods largely follow the true weight trajectory, whereas a later segment may contain a substantial number of contaminating measurements. When clustering is applied to the entire time series, the severely contaminated time window can distort posterior cluster-membership probabilities, leading to misclassification of observations from the true trajectory and distortion of the estimated mean trajectory.

A potential limitation of the current method is its assumption of a single contiguous contamination window. In practice, when multiple contaminated segments are present, the method may either merge them into a single, broader window or fail to detect them if the contamination is too dispersed. In such cases, the affected observations are ultimately treated as isolated outliers during the final data-refinement step. This design choice is motivated in part by practical considerations specific to the current application. In the Project STAR data, Staff-confirmed weights are sparse but serve as reliable reference points for stabilizing the clustering step. When multiple small contaminated segments exist, it is often infeasible to fit separate mixture models within each segment while effectively leveraging this reference information, as many segments contain few observations and no Staff-confirmed weights. Although the current method performs well for the weight data collected in the Project STAR study, more complex data streams may exhibit multiple temporally separated contamination segments. Extending the method to detect and accommodate multiple contaminated intervals is therefore an important direction for future research. This problem is closely related to multiple change-point detection in time series (Hawkins, 2001).

Several other extensions of the proposed data-cleaning method point toward a broader research agenda in which dense biomedical data streams are cleaned, updated, and modeled within a unified framework. A natural first direction is to extend the procedure from the current offline setting to an online or prospective framework. The present method is designed for retrospective data, where an entire subject-specific weight trajectory is available prior to data cleaning. In many digital health applications, however, observations arrive sequentially over time, and the key challenge is to determine whether a newly collected observation, or a short batch of recent observations, should be retained or flagged in real time.

This problem is closely related to the growing literature on anomaly detection for streaming time-series data, which emphasizes continuously arriving observations, evolving baseline behavior, and the need for efficient sequential decision rules (Ahmad et al., 2017; Mfondoum et al., 2024; Xie and Qiu, 2023). A distinctive feature of our setting, however, is the availability of sparse but highly reliable staff-confirmed observations from scheduled assessment visits. Incorporating such labeled reference measurements into an online framework remains an open methodological challenge. One possible direction is to update latent cluster membership or trajectory estimates sequentially while treating these staff-confirmed observations as intermittent hard constraints, which warrants further investigation.

One limitation concerns the use of spline-based refinement in the presence of large temporal gaps. Although the current implementation adapts the smoothing structure to the observation time points, irregular and intensive longitudinal data remain challenging because measurements may be sparse over portions of the time interval. In practice, when a subject has long sub-intervals with little or no data, the fitted smoothing spline in those regions may be driven primarily by observations far from the gaps. This can reduce the stability of the estimated model and, in turn, affect residual-based screening near the gap boundaries (Eekhout et al., 2023). More broadly, the spline literature emphasizes that practical performance depends heavily on data support and tuning choices, and caution is warranted when interpreting smooth relationships in regions with limited or no data coverage (Perperoglou et al., 2019). Future work could therefore explore alternatives that are more robust to irregularity in observation times, such as local kernel smoothing with adaptive bandwidths, state-space models, or gap-aware smoothing procedures.

Another direction for improvement is to generalize the current subject-specific cleaning procedure using baseline covariate information. At present, the method is driven primarily by the observed weight data and the staff-confirmed study assessment weights. However, a substantial body of literature on body-weight and BMI trajectories indicates that demographic and background characteristics—such as sex, age, race/ethnicity, and education—are associated with distinct trajectory patterns (∅stbye et al., 2011; Dhana et al., 2016). This suggests that participant-level information available at baseline could be incorporated as prior information to improve the identification of implausible observations. For example, one could consider a hierarchical extension in which the expected trajectory range or the prior probability of belonging to the true cluster is informed not only by the staff-confirmed observations but also by subject-level covariates. Such an extension may be particularly valuable when staff-confirmed observations are sparse.

Finally, the current method does not explicitly model serial correlation within each subject’s repeated weight measurements. This choice is deliberate: the primary goal of this work is data cleaning rather than efficient estimation or forecasting under a fully specified longitudinal dependence model. Nevertheless, repeated measurements from the same individual are typically positively correlated, and standard longitudinal-data references note that ignoring within-subject correlation can lead to biased uncertainty quantification and invalid inference when correlation itself is the target of inference (Schober and Vetter, 2018). In the present setting, our working perspective is that robust identification of outliers and contaminated segments should take priority, with more detailed dependence modeling deferred to downstream analyses. However, it warrants further investigation if consideration of temporal correlation can improve data cleaning.

## Acknowledgements

This work is supported by the NIH Grant R01-DK119244. The content is solely the responsibility of the authors and does not necessarily represent the official views of the National Institutes of Health.

## Data Availability Statement

Information regarding the Project STAR trial is available at ClinicalTrials.gov (Identifier: NCT04116853). Data access requests may be directed to the study investigators.

## References

Ahmad, S., Lavin, A., Purdy, S., and Agha, Z. (2017). Unsupervised real-time anomaly detection for streaming data. Neurocomputing, 262, 134–147.

Bent, B., Goldstein, B. A., Kibbe, W. A., and Dunn, J. P. (2020) Investigating sources of inaccuracy in wearable optical heart rate sensors. NPJ Digital Medicine, 3(1), 18.

Biernacki, C., Celeux, G., and Govaert, G. (2000). Assessing a mixture model for clustering with the integrated completed likelihood. IEEE Transactions on Pattern Analysis and Machine Intelligence, 22(7), 719–725.

Canali, S., Schiaffonati, V., and Aliverti, A. (2022). Challenges and recommendations for wearable devices in digital health: Data quality, interoperability, health equity, fairness. PLOS Digital Health, 1(10), e0000104.

Dhana, K., van Rosmalen, J., Vistisen, D., Ikram, M. A., Hofman, A., Franco, O. H., and Kavousi, M. (2016). Trajectories of body mass index before the diagnosis of cardiovascular disease: a latent class trajectory analysis. European Journal of Epidemiology, 31(6), 583–592.

Daniore, P., Nittas, V., Haag, C., Bernard, J., Gonzenbach, R., and von Wyl, V. (2024). From wearable sensor data to digital biomarker development: ten lessons learned and a framework proposal. NPJ Digital Medicine, 7(1), 161.

Dempster, A. P., Laird, N. M., and Rubin, D. B. (1977). Maximum likelihood from incomplete data via the EM algorithm. Journal of the Royal Statistical Society: Series B, 39(1), 1–38.

Dunn, J., Runge, R., and Snyder, M. (2018). Wearables and the medical revolution. Personalized Medicine, 15(5), 429–448.

Eekhout, I., van Buuren, S., Visser, B., Bink, M. C., and Huisman, A. (2023). Longitudinal individual predictions from irregular repeated measurements data. Scientific reports, 13(1), 952.

Farias, F. A. C. D., Dagostini, C. M., Bicca, Y. D. A., Falavigna, V. F., and Falavigna, A. (2020). Remote patient monitoring: a systematic review. Telemedicine and e-Health, 26(5), 576–583.

Gu, B., Kim, H. S., Kim, H., and Yoo, J. I. (2026). Advancements in Wearable Sensor Technologies for Health Monitoring in Terms of Clinical Applications, Rehabilitation, and Disease Risk Assessment: Systematic Review. JMIR mHealth and uHealth, 14(1), e76084.

Hawkins, D. M. (2001). Fitting multiple change-point models to data. Computational Statistics and Data Analysis, 37(3), 323–341.

Hicks, J. L., Althoff, T., Sosic, R., Kuhar, P., Bostjancic, B., King, A. C., … and Delp, S. L. (2019). Best practices for analyzing large-scale health data from wearables and smartphone apps. NPJ Digital Medicine, 2(1), 45.

Mfondoum, R. N., Ivanov, A., Koleva, P., Poulkov, V., and Manolova, A. (2024). Outlier detection in streaming data for telecommunications and industrial applications: A survey. Electronics, 13(16), 3339.

Mehrang, S., Helander, E., Pavel, M., Chieh, A., and Korhonen, I. (2015). Outlier detection in weight time series of connected scales. In 2015 IEEE international conference on bioinformatics and biomedicine (BIBM), 1489–1496, IEEE.

Morita, P. P., Sahu, K. S., and Oetomo, A. (2023). Health monitoring using smart home technologies: scoping review. JMIR mHealth and uHealth, 11, e37347.

∅stbye, T., Malhotra, R., and Landerman, L. R. (2011). Body mass trajectories through adulthood: results from the National Longitudinal Survey of Youth 1979 Cohort (1981–2006). International journal of epidemiology, 40(1), 240–250.

Perperoglou, A., Sauerbrei, W., Abrahamowicz, M., and Schmid, M. (2019). A review of spline function procedures in R. BMC medical research methodology, 19(1), 46.

Piwek, L., Ellis, D. A., Andrews, S., and Joinson, A. (2016). The rise of consumer health wearables: promises and barriers. PLoS Medicine, 13(2), e1001953.

Pyper, E., McKeown, S., Hartmann-Boyce, J., and Powell, J. (2023). Digital health technology for real-world clinical outcome measurement using patient-generated data: systematic scoping review. Journal of Medical Internet Research, 25, e46992.

Ross, K. M., Shankar, M. N., Qiu, P., Tian, Z., Swanson, T. N., Shetty, A., … and Perri, M. G. (2024). Design of Project STAR: A randomized controlled trial evaluating the impact of an adaptive intervention on long-term weight-loss maintenance. Contemporary Clinical Trials, 146, 107707.

Ross, K. M., Shankar, M. N., Qiu, P., Tian, Z., Ruiz, J., Anthony, L., and Perri, M. G. (2025). Adaptive vs monthly support for weight-loss maintenance: a randomized clinical trial. JAMA Network Open, 8(9), e2532681.

Sameh, A., Rostami, M., Oussalah, M., Korpelainen, R., and Farrahi, V. (2024). Digital phenotypes and digital biomarkers for health and diseases: a systematic review of machine learning approaches utilizing passive non-invasive signals collected via wearable devices and smartphones. Artificial Intelligence Review, 58(2), 66.

Schober, P., and Vetter, T. R. (2018). Repeated measures designs and analysis of longitudinal data: if at first you do not succeed—try, try again. Anesthesia & Analgesia, 127(2), 569–575.

Shaw, J. L., Bannuru, R. R., Beach, L., ElSayed, N. A., Freckmann, G., Füzéry, A. K., … and Venner, A. A. (2024). Consensus considerations and good practice points for use of continuous glucose monitoring systems in hospital settings. Diabetes Care, 47(12), 2062–2075.

Shiffman, S., Stone, A. A., and Hufford, M. R. (2008). Ecological momentary assessment. Annual Review of Clinical Psychology, 4(1), 1–32.

Xie, X., and Qiu, P. (2023). Control chart for dynamic process monitoring with an application to air pollution surveillance. Annals of Applied Statistics, 17, 47–66.

Wood, S. N. (2017). Generalized Additive Models: An Introduction with R, 2nd edition. CRC Press, Boca Raton.

